# A Pilot Randomized Controlled Trial of Immersive versus Non-immersive Group-Based Activity: Effects on Engagement and Attention Control

**DOI:** 10.64898/2026.12.02.26369134

**Authors:** Sheriff Ibrahim, Tarun Katapally

## Abstract

**Background:** Digital health interventions use technologies such as mobile applications and web-based platforms to promote health and well-being, but their effectiveness may depend on user engagement, defined as a person’s involvement with an intervention, including attention to, interest in, and interaction with its content. Engagement is also an important consideration in health professional education and training; for example, in blended training courses in Guinea, 23% of enrolled trainees dropped out, and the overall success rate was 55%, compared with 80% among those who completed the course. User engagement is often low in real-world settings, and evidence of delivery strategies that improve it remains limited. Immersive virtual reality delivered through head-mounted displays may increase user engagement by obscuring the surrounding environment and directing attention to the intervention, but evidence of an advantage over non-immersive delivery is mixed. Whether group-based activities can feasibly be delivered through immersive platforms to university students, who commonly experience depression, anxiety, and stress, is unclear. A definitive randomized controlled trial (RCT) would be premature without first establishing the feasibility of trial procedures and preliminary estimates of differences between delivery formats.

**Methodology:** This pilot RCT was conducted at Western University, Canada, among undergraduate students aged 18–23 years. Of 128 eligible students emailed to provide their availability, 66 responded and were randomized to the immersive XR condition (n = 35) or the non-immersive, web-based condition (n = 31). Randomization was stratified by age, gender, and prior XR experience. Of the 66 randomized students, 23 attended their scheduled sessions, provided informed consent, and completed all study procedures (immersive: n = 12; non-immersive: n = 11). Feasibility proportions were estimated using Bayesian beta-binomial models with Beta (1,1) priors and assessed against prespecified benchmarks. Engagement was measured using the User Engagement Scale–Short Form, and attention control using the Attention Control Scale–Short Form. Between-condition differences were estimated using Bayesian robust regression models with condition as the sole predictor. The standardized mean difference (Cohen’s d) was estimated using a weakly informative Normal (0, 0.5) prior, with skeptical Normal (0, 0.3) and non-informative Normal (0, 10) priors used in sensitivity analyses. Results were summarized using posterior estimates, 95% credible intervals (CrI), and posterior probabilities of positive or negative effects. Analyses were conducted in R using brms and CmdStan.

**Result:** Age and gender were similar between groups, whereas prior XR experience differed. Recruitment was 0.52 (95% CrI: 0.43 to 0.60), participation was 0.35 (95% CrI: 0.24 to 0.47), and protocol completion among attendees was 0.96 (95% CrI: 0.86 to 1.00). Engagement was higher under immersive than non-immersive delivery (d = 0.47, 95% CrI: −0.15 to 1.09; probability of direction 0.93), but the estimate was inconclusive and sensitive to the prior (d = 0.28 to 0.78) given the small analytic sample. For attention control, the posterior was centred close to zero with a small negative estimate (d = −0.16, 95% CrI: −0.80 to 0.47; probability of direction 0.70), and estimates remained small across priors (d = −0.09 to −0.28).

**Conclusion:** Students who attended completed the group-based activity in both delivery formats, but participation after randomization was low. Engagement estimates were higher in immersive delivery conditions, while attention control showed no clear difference between conditions but were inconclusive. As a pilot study designed to assess feasibility and generate preliminary estimates, these findings inform the design of a definitive trial. Future definitive trial should improve participation, base its sample size on a prespecified effect size, assess engagement across repeated sessions, and evaluate a real mental health program in its intended population.

## Background

Digital health interventions use technologies such as mobile applications and web-based platforms to promote health and well-being, and have been widely used to support mental health (De Witte et al., 2021). The effectiveness of these interventions may depend on user engagement, which refers to a person’s involvement with an intervention, including their attention to, interest in, and interaction with its content (Perski et al., 2017). Greater user engagement with digital health interventions has been associated with better health outcomes (Gan et al., 2021). For example, in a randomized trial of an online intervention for depression, participants’ usage patterns were related to the size of their symptom improvement, suggesting that the same intervention can produce different outcomes depending on the extent of user engagement (Donkin et al., 2013). Engagement is also a challenge in training health professionals, where participation and completion determine whether the intended learning reaches the people delivering care. In blended e-learning courses, nearly three in ten trainees dropped out before completion, and completion rates differed by more than ten percentage points between courses (Millimouno et al., 2022). However, in real-world settings, user engagement with digital health interventions is often low (Lipschitz et al., 2023). For example, a panel-based analysis of mental health applications found that fewer than 4% of users remained active 15 days after installation (Baumel et al., 2019). The reported reasons for user disengagement include technical difficulties, limited personalization, unmet needs for social connection, and low digital literacy (Borghouts et al., 2021; O’Connor et al., 2016). Despite these barriers, evidence on digital intervention delivery strategies that improve user engagement remains limited (Grady et al., 2023).

Extended reality (XR) technologies, including virtual reality delivered through head-mounted displays, may help address user disengagement in digital health interventions by creating immersive digital environments that simulate real-world experiences. By immersing users in virtual environment, XR offers opportunities to deliver digital health interventions and health-promotion activities while providing controlled settings for therapeutic exposure and skills development (Yuan et al., 2023). Immersive virtual reality has demonstrated feasibility and acceptability across a range of healthcare interventions (Snoswell & Snoswell, 2019), while systematic reviews suggest potential engagement-related benefits in physical activity promotion (Mocco et al., 2024). Head-mounted virtual reality has been reported to elicit behavioural and engagement responses that more closely resemble those observed in real-world settings than screen-based delivery (Hepperle & Wölfel, 2023), potentially due to the environment isolation it provides (Fusco & Tieri, 2022). Unlike mobile applications and web-based platforms that expose users to physical and digital distractions, head-mounted displays can obscure the surrounding environment and direct attention towards the intervention. This immersive environment may also influence attention control, defined as the ability to maintain focus, resist distraction, and shift attention as required (Derryberry & Reed, 2002). However, evidence for an engagement advantage of XR remains mixed across populations (Bonneterre et al., 2025). Moreover, the specialized equipment and technical resources requires for XR may limit its accessibility and implementation (Kouijzer et al., 2023).

User engagement with digital health interventions is particularly important among university students, given the substantial mental health needs in this population and the growing use of digital platforms to deliver support. Umbrella-review evidence indicates that depression, anxiety, and stress-related difficulties are prevalent among university students (Paiva et al., 2025). In response to these needs, campus health services increasingly use digital platforms to deliver mental health and well-being support (Xiao et al., 2017), and evidence suggests that these interventions can improve students’ psychological well-being, with small but statistically significant effects (Harith et al., 2022). XR offers a potential alternative for delivering such interventions, with immersive environments potentially supporting user engagement. University students may be a suitable population for exploring this approach, given their reported exposure to and positive attitudes towards virtual and augmented reality (Stojšić et al., 2020) and high digital literacy. However, direct experience with immersive head-mounted displays appears to remain moderate (Kamińska et al., 2022).

Evaluation of immersive delivery among university students should reflect how mental health promotion activities are commonly delivered. Many such activities are offered in group settings rather than exclusively to individuals (Raymond et al., 2023). Group-based delivery involves health-promotion or therapeutic activities facilitated for several participants simultaneously (Tran et al., 2024), and allows a single facilitator to reach multiple participants (De Sanctis et al., 2026). This delivery mode therefore provides a relevant context for examining immersive delivery. In this study, a group-based activity served as a proxy for the content of a future mental health program, with the group format held constant across both conditions. Consequently, differences between conditions could be attributed more directly to the mode of delivery rather than to differences in group format. Multi-user virtual reality has been associated with greater perceived presence and co-presence than two-dimensional screen-based environments (Dey et al., 2024), However, it remains unclear whether group-based activities can be feasibly delivered through immersive platforms to university students and whether immersive delivery yields higher engagement than delivery of the same activity through a web-based platform. Few studies have isolated delivery format in this way, and evidence regarding feasibility in university student populations remains limited (Funao et al., 2025).

A definitive randomized controlled trial (RCT) would be premature without first establishing whether the proposed trial procedures are feasible and obtaining preliminary estimates of the differences between delivery formats. This pilot RCT addressed two preliminary questions, the first concerned trial feasibility including, i) recruitment, defined as the proportion of eligible students who initially expressed interest and were subsequently randomized; ii) participation, defined as the proportion of randomized students who attended their scheduled session; and iii) completion, defined as the proportion of attendees who completed all study procedures. The second concerned preliminary estimates of between-condition differences in participant-reported engagement and attention control to inform the design of a future definitive trial. Given their typically small samples, pilot studies are generally not designed to support confirmatory hypothesis testing. Instead, they can provide preliminary effect estimates with explicitly quantified uncertainty. Bayesian methods offer a suitable framework for addressing these objectives because they provide direct probability statements about feasibility measures, quantify uncertainty between-condition differences, and can inform the design of subsequent definitive trials (Maleyeff et al., 2025; Willan & Thabane, 2020).

### Study Objective

This pilot RCT aimed to inform the design of a definitive trial comparing a group-based activity delivered through an immersive XR platform with the same activity delivered through a non-immersive, web-based platform among undergraduate university students. The primary objective was to assess the feasibility of the trial procedures by estimating recruitment, participation, and protocol completion proportions using Bayesian methods and comparing them with prespecified feasibility benchmarks. The secondary objective was to estimate the between-condition difference in participant-reported engagement and participant-reported attention control examined as an exploratory outcome. To assess the sensitivity of the estimated between-condition differences to prior assumptions, the outcome models were fitted using three prior specifications.

## Methods

### Study Design

This study is a parallel, two-arm pilot RCT comparing a group-based activity delivered through an immersive XR platform with the same activity delivered through a non-immersive, web-based platform. Participants were individually randomized to one of the two conditions and attended group sessions comprising participants assigned to the same condition. The activity served as a proxy for the content of a future mental health program, allowing the delivery format to be evaluated independently of clinical content. The primary outcomes were trial feasibility, assessed through recruitment, participation, and protocol completion. Participant-reported engagement was the secondary outcome, while participant-reported attention control was examined as an exploratory outcome. This study is reported in accordance with the Consolidated Standards of Reporting Trials (CONSORT) 2010 statement (Schulz et al., 2010), the extension for randomized pilot and feasibility trials (Eldridge et al., 2016), and the extension for trials with patient-reported outcomes (Calvert et al., 2013).

### Study Settings and Research Team

All group-based activity sessions were conducted in the Digital Epidemiology and Precision Health (DEPtH) Laboratory at Western University. Participants completed sessions in two adjoining rooms, while the research team monitored and facilitated sessions remotely from a third adjoining room that housed the research workstation and the data storage servers. The research team comprised of the principal scientist, a doctoral candidate responsible for study design, recruitment, implementation, data management, and coordination, and three trained research assistants.

### Participants and Recruitment

Participants were undergraduate students at Western University. Eligible criteria included being 18 to 23 years old, being able to communicate in English, being willing to participate in either study condition, and being able to provide informed consent. Recruitment used a multichannel outreach strategy involving the university’s mass email system, targeted Instagram posts, and physical posters. Recruitment materials directed interested students to an online survey containing study information and an eligibility screening questionnaire (Appendix 1). In total, 128 students expressed interest and met the eligibility criteria. The principal investigator contacted them by email to collect their availability for a group-based activity session scheduled between April 1 and May 1, 2026. Of these students, 66 provided their availability and were randomized to a study condition. Participants were then scheduled for a session based on their availability. Students who were scheduled but did not attend were classified as non-participants for the attendance-based feasibility outcome. Participants who attended their schedule session received a CAD $25 Amazon gift card after completing their session. Figure 1 showing a group-based activity carried out the immersive environment (Supplementary File).

**Figure 2:**
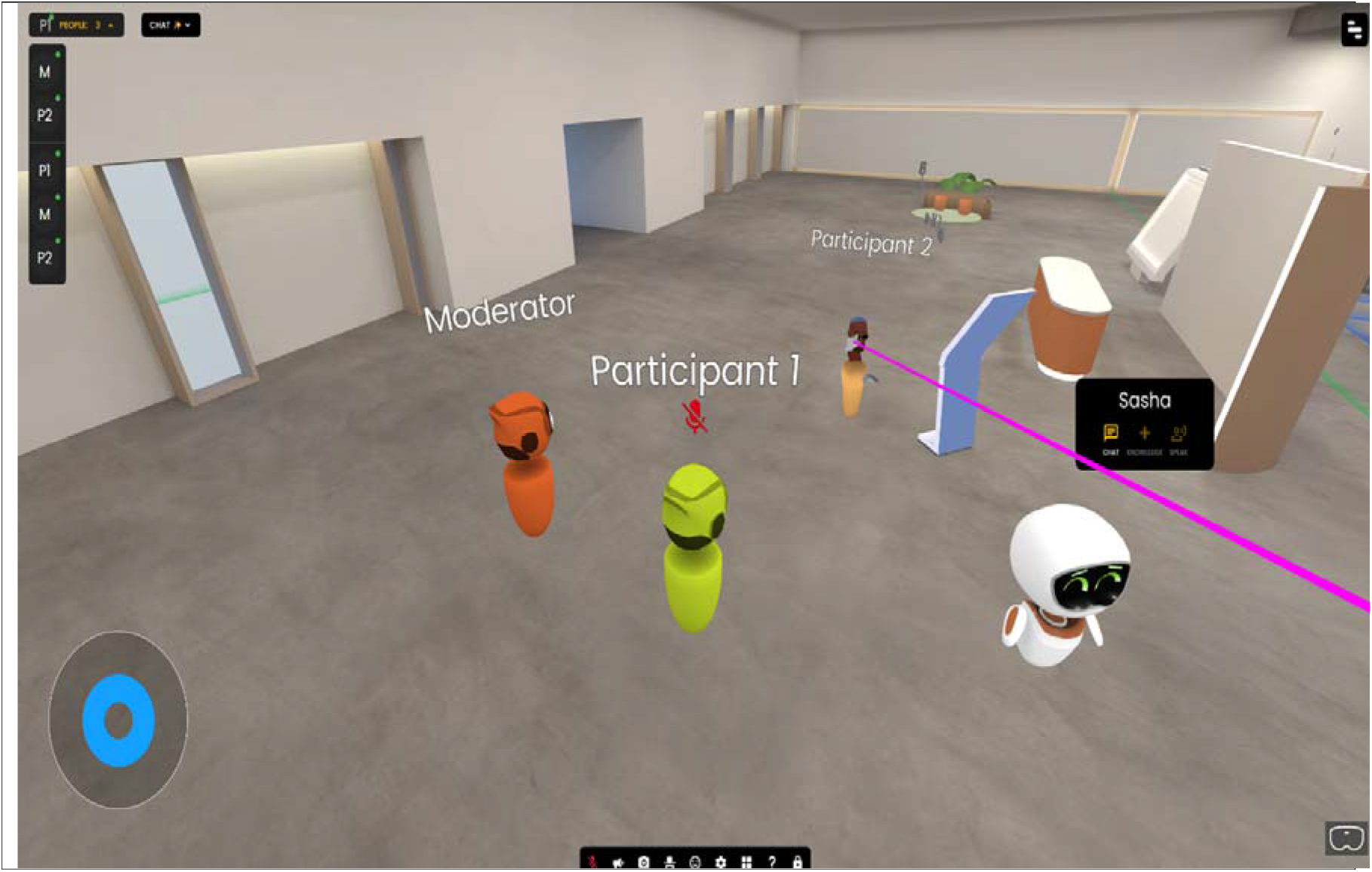
An Immersive Group Participant and a group-based activity in the immersive environment.

### Randomization, Allocation Concealment and Blinding

Students who provided their availability were randomized to the immersive or non-immersive arm using a computer-generated sequence stratified by age, gender, and prior experience with immersive technologies. The allocation sequence was stored in a password-protected file accessible only to the principal scientist. Allocation assignments were released to session facilitators before each session. Participants were not informed of their assigned condition before the session. Recruitment materials used neutral descriptions, including “immersive technology” and “digital health technologies,” rather than naming the specific platforms, to limit expectations associated with either delivery format.

Blinding of participants and facilitators was not feasible because the delivery formats were visibly different as the immersive condition required a head-mounted display, whereas the non-immersive condition used web-based videoconferencing. Outcomes were collected using standardized, self-administered questionnaires administered under the same procedures in both conditions, thereby minimizing reliance on facilitator judgment during outcome assessment.

### Study Conditions and Procedures

Participants attended one laboratory session. Sessions were conducted on separate days for the two conditions to minimize cross-condition exposure and scheduling overlap. Nine sessions were conducted in total, five in the immersive condition and four in the non-immersive condition. The target group size was four participants per session; actual group sizes ranged from two to four because of variation in attendance. In the immersive condition, participants used Meta Quest 3 head-mounted displays to join a virtual meeting environment hosted on FrameVR. In the non-immersive condition, participants joined the same group-based activity through a secure Zoom meeting link sent by email upon arrival and accessed the meeting using their personal laptops. Participants in both conditions wore the laboratory’s noise-cancelling headphones. Sessions lasted 45–60 minutes and followed the same activity content, facilitator instructions, target group size, session duration, and data collection procedures. The planned difference between conditions was the delivery format. Participants remained seated throughout the activity to minimize variation associated with physical movement.

Before each session, the research team prepared four participant stations with uniquely labelled equipment. Each station was assigned a randomly generated participant identification number and an activity record sheet (Appendix 2), which research assistants completed during the session. Upon arrival, participants verified their identity and recorded their attendance on a sign-in sheet (Appendix 3). Participants then accessed the platform corresponding to their assigned condition and completed the informed consent process within that platform, either in the virtual environment or through the web-based platform.

Following consent, the principal scientist delivered a standardized orientation explaining the purpose of the equipment, the use of participant identification and equipment numbers to link study data confidentially, and the procedures to be followed during the session such as sitting all through their session and raising their hand if they needed help with the equipment.

Participants then completed a 5–10-minute familiarization period with their assigned platform. In the immersive condition, this involved becoming familiar with the virtual reality system; in the non-immersive condition, it involved a guided practice session using the videoconferencing platform. Familiarization was intended to reduce technology-related anxiety and the influence of novelty on participants’ experiences. Participants then took part in the group-based activity and completed the post-activity questionnaire immediately afterward (Appendix 4). The study set up is presented in Appendix 5

### Equipment

The equipment used to deliver the group-based activity and collect study data is summarized in Table 1 including its purpose, the data captured and the condition in which it was used (Supplementary File).

**Table 1:** Equipment, Purpose, Data Captured and Condition.

| **Equipment** | **Purpose** | **Data Captured** | **Condition** |
|---|---|---|---|
| Meta Quest 3 head-mounted display and controllers | Delivers the immersive environment | Event logs | Immersive |
| Web-based video conferencing platform - Zoom | Delivers the non-immersive condition | None | Non-Immersive |
| Noise-cancelling headphones | Standardize the auditory environment | None | Both |
| Research Workstation | Support the delivery and monitoring of the group-based activity | None | Both |
| Activity Record Sheet | Document activity timing and major events | Time and major event | Both |
| Qualtrics Survey platform | Collect self-reported outcomes | Engagement and attention control scores | Both |
| Apple iPad | Support data transfer | Study data transferred between systems | Both |
| Network attached storage (NAS) | Store and manage study data | Study dataset and associated files | Both |

### Outcomes

The primary outcomes were feasibility which included recruitment, participation, and protocol completion. The secondary outcome was participant-reported engagement, measured immediately after the group-based activity using the User Engagement Scale–Short Form – UES-SF (O’Brien et al., 2018), the UES-SF is a validated multidimensional self-report instrument designed to assess engagement with digital and technology-mediated experiences. The UES-SF consists of 12 items rated on a five-point Likert scale, ranging from 1 (strongly disagree) to 5 (strongly agree), with intermediate responses of 2 (disagree), 3 (neither agree nor disagree), and 4 (agree). Items 4, 5, and 6 were reverse coded before scoring. The overall engagement score was calculated as the mean of the 12 item scores, yielding a possible range of 1 to 5, with higher scores indicating greater user engagement. Attention control was an exploratory outcome, measured using the Attention Control Scale–Short Form (Derryberry & Reed, 2002), a measure of attentional focusing and shifting. The scale was administered immediately after the group-based activity and consists of 10 items rated on a four-point scale: 1 (almost never), 2 (sometimes), 3 (often), and 4 (always). Total scores range from 10 to 40, with higher scores indicating greater attentional control. Because the study involved a single session, scores are interpreted as participants’ self-reported attention control and not as a change in trait attention control. The timing of outcome measurement is summarized in Table 2 (Supplementary File).

**Table 2:** Measures and timing of measurement.

| **Measure** | **Source** | **Before Group-based Activity** | **Group-Based Activity (45-60 minutes)** | **After Group-based Activity** |
|---|---|---|---|---|
| Engagement (UES-SF) | Survey | - | - | X (UES-SF) |
| Attention control (ATTC-SF) | Survey | - | - | X (ATTC-SF) |

### Sample Size

No formal a priori sample size calculation was conducted, consistent with the pilot and feasibility design (Leon et al., 2011). Instead, the sample was determined by the recruitment process and the need to estimate feasibility proportions and preliminary between-condition differences. Students who expressed initial interest were screened for eligibility, and those who provided their availability were randomized. The resulting sample was used to estimate recruitment, participation, and protocol completion, with uncertainty quantified using posterior distributions and evaluated against prespecified feasibility benchmarks.

### Data Collection, and Management

Survey responses were streamed in real time to the Western University’s Qualtrics account and archived to a network-attached storage server after each session. Data capture, storage, and analysis were conducted within the institution’s secure infrastructure. Datasets were organized using sessions, participants, and device identifiers. Device-specific file formats were converted as required to facilitate data integration and analysis. Data quality was assessed through automated validation checks and cross-verification of survey timestamps against session times documented manually by research assistants. Analytic datasets did not include any personally identifiable information and used coded participant identifiers. Access to the study data was restricted to the principal scientist. Figure 2 describes the study design diagram

**Figure 3:**
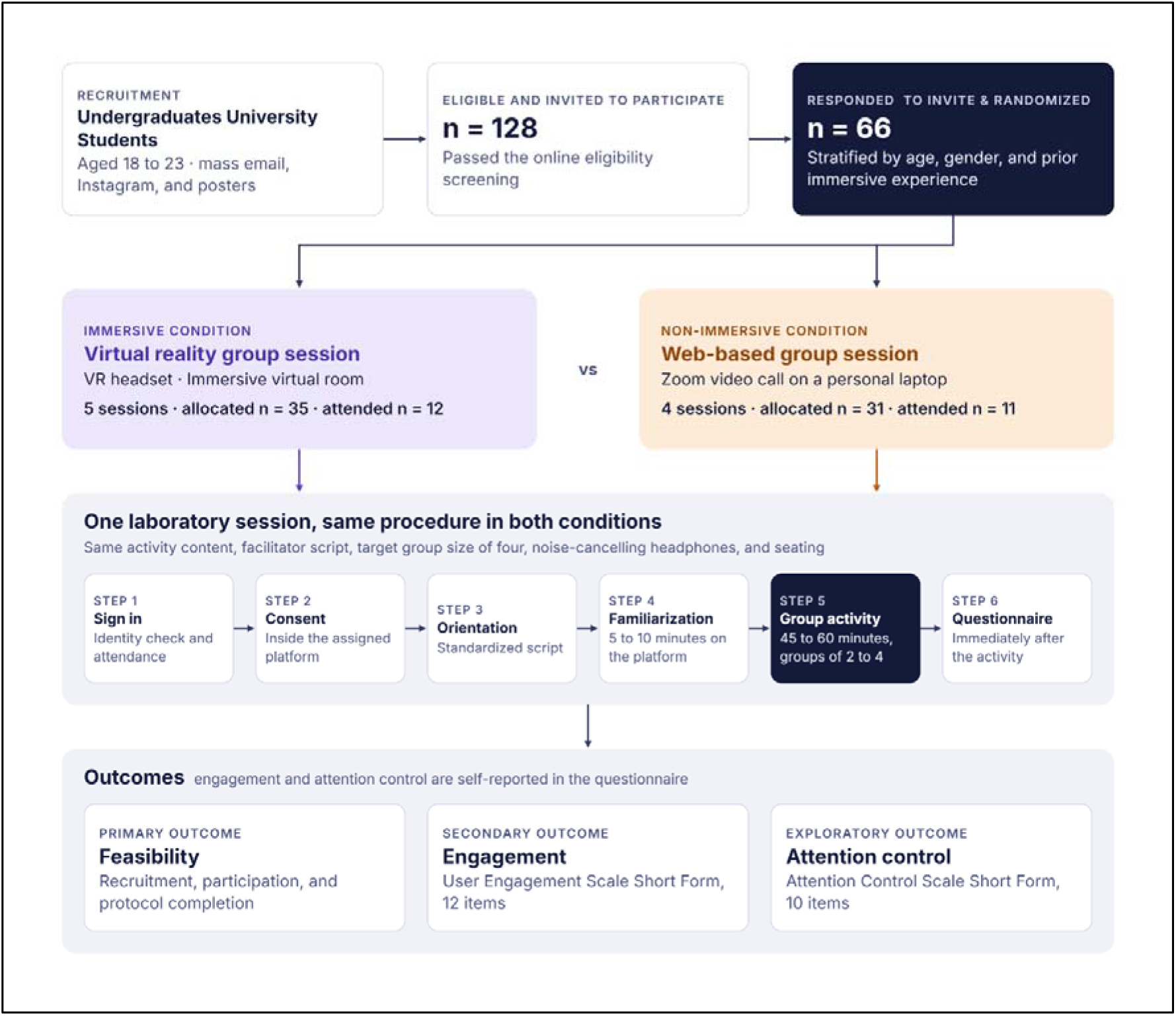
Study design diagram.

### Statistical Analysis

All analyses were conducted in R (version 4.6.1) within a Bayesian estimation framework. This approach was used to estimate the magnitude and uncertainty of feasibility proportions and between-condition differences rather than relying on binary decisions from null-hypothesis significance testing. Reporting followed the Bayesian Analysis Reporting Guidelines (Kruschke, 2021). Continuous baseline variables were summarized as means and standard deviations, while categorical variables were summarized using frequencies and percentages. Baseline comparisons used t-tests and chi-square or Fisher’s exact tests as appropriate. These comparisons were interpreted descriptively rather than as confirmatory hypothesis tests. Outcome analyses included participants who attended their scheduled session and provided outcome data. Participants who did not attend contributed to the feasibility analyses but not to the outcome analyses. All attendees completed the self-report outcome measures, and no questionnaire data required imputation.

### Feasibility Outcomes

Each feasibility outcome was modelled as a binomial proportion with a uniform Beta (1, 1) prior. The resulting posterior distribution was obtained by combining the prior with the observed numbers of successes and failures for recruitment, participation and completion. For each outcome, the posterior mean, the 95% equal-tailed credible interval (CrI), and posterior probabilities of meeting or exceeding benchmarks of 10%, 20%, 30%, 40%, 50%, and 60% were reported. These benchmarks were intended to characterize the posterior distribution across a range of feasibility thresholds and to support consideration of progression to a definitive trial, rather than to reduce feasibility to a single binary success-or-failure decision.

### Engagement and Attention Control

Between-condition differences in engagement and attention control were estimated with Bayesian regression models fitted with the brms package (Bürkner, 2017). Each model included study condition as the only predictor. Additional covariates were not included because of the small sample size. A robust Student-t likelihood was used to reduce sensitivity to potential outlying observations. Outcome scores were standardized using the overall sample mean and standard deviation before model fitting. Accordingly, the condition coefficient represented the standardized mean difference between the immersive and non-immersive conditions, expressed as Cohen’s (d), with positive values indicating higher scores in the immersive condition.

Participants attended sessions in groups of two to four. Consequently, observations from participants attending the same session may have been correlated. Session-level clustering was not modelled because only nine sessions were conducted; this limitation was considered when interpreting the uncertainty and generalizability of the estimates. Because no directly comparable estimate of the effect of immersive versus web-based delivery on engagement and attention control were available, the primary models used a weakly informative prior for the condition effect rather than a prior derived from unrelated studies. The condition coefficient on the standardized scale was assigned a weakly informative Normal (0, 0.5) prior, which places most of the prior probability on small-to-moderate effects and treats very large effects as unlikely. The residual standard deviation was assigned a Student-t (3, 0, 1) prior, and the degrees-of-freedom parameter of the Student-t likelihood was assigned a Gamma (2, 0.1) prior. These priors were intended to regularize estimation while allowing the observed data to inform the posterior distributions.

Prior sensitivity was assessed by refitting each outcome model using two alternative priors for the condition effect, a skeptical Normal (0, 0.3) prior and a non-informative Normal (0, 10) prior. The resulting estimates were compared with those from the primary specification to assess the extent to which conclusions depended on prior assumptions.

Prior predictive simulations were conducted before model fitting, and model fit was evaluated using posterior predictive checks. For each outcome and prior specification, the posterior mean standardized difference, 95% CrI, and probability of direction were reported. The probability of direction was defined as the posterior probability that the effect was positive or negative, according to the direction of the estimated effect.

Convergence was assessed using the potential scale reduction factor (R-hat), with values below 1.01 considered acceptable, effective sample sizes of at least 1,000 for all parameters, and the absence of divergent transitions. All models were fitted using four Markov Chain Monte Carlo, with 4,000 iterations per chain, including 2,000 warm-up iterations.

### Ethics

The study was approved by the Western University Research Ethics Board before recruitment materials were distributed, and all procedures followed the Tri-Council Policy Statement on Ethical Conduct for Research Involving Humans (TCPS 2).

## Results Participant Flow

Of the 128 eligible students invited to provide their availability, 66 (51.6%) responded and were randomized, 35 to the immersive condition and 31 to the non-immersive condition. Of those randomized, 23 (34.8%) attended their scheduled session and provided informed consent, including 12 in the immersive condition and 11 in the non-immersive condition. Attendance rates were similar between conditions, at 34.3% (12 of 35) in the immersive condition and 35.5% (11 of 31) in the non-immersive condition. The remaining 43 randomized participants did not attend their scheduled sessions. All 23 attendees completed the full study procedure and provided complete outcome data. The final analytic sample comprised of 23 participants as shown in Figure 3 (Supplementary File)

**Figure 4:**
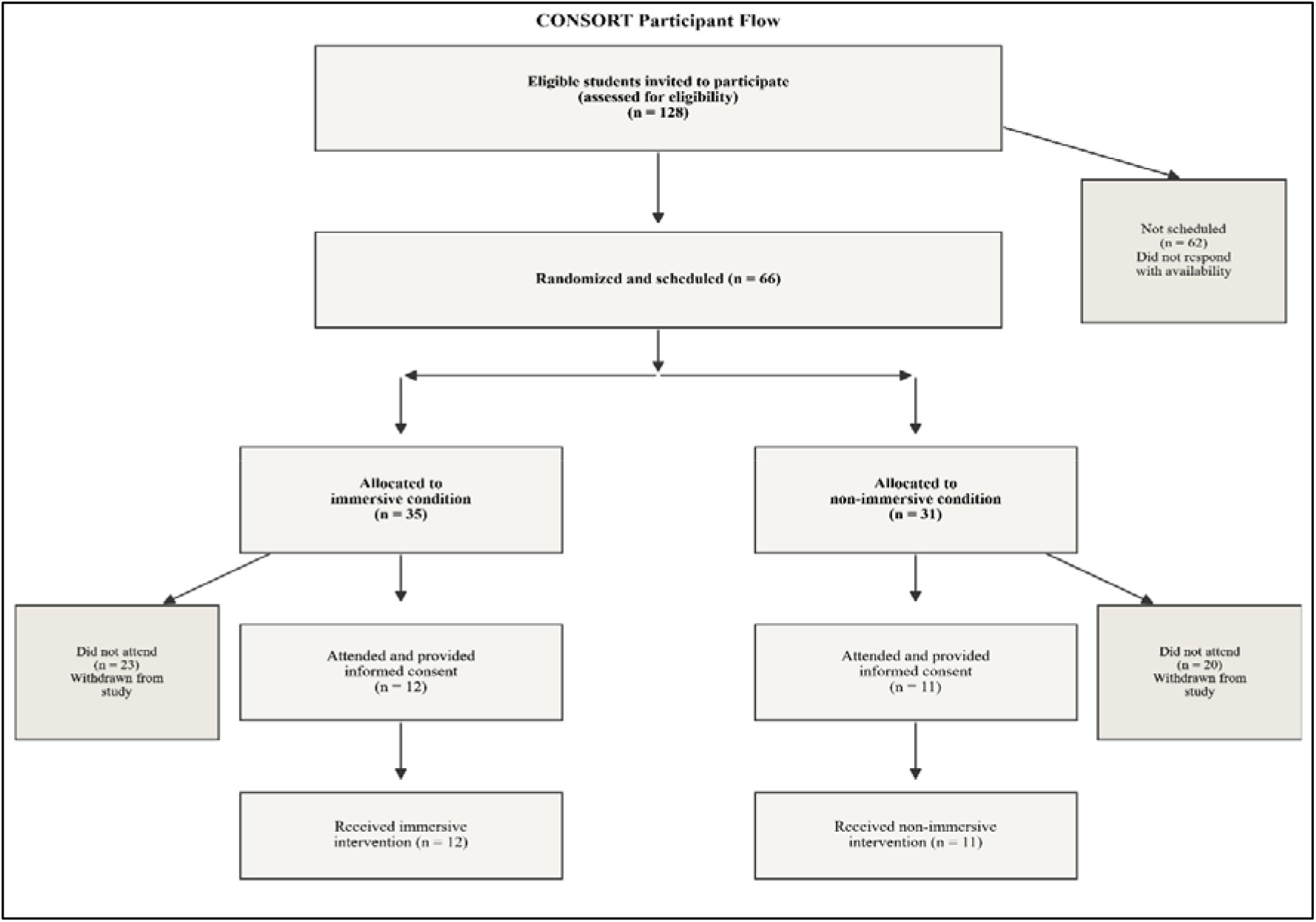
CONSORT Participant Flow.

Table 3 presents participants’ baseline characteristics and descriptive summaries of the outcome measures by study condition (N = 23). Both conditions were broadly comparable in age, gender distribution, and academic year. Mean age was 19.8 years (SD = 1.3) in the immersive condition and 20.5 years (SD = 1.4) in the non-immersive condition (p = 0.287). Female participants accounted for 8 (66.7%) of those in the immersive condition and 8 (72.7%) in the non-immersive condition (p = 1.00). The distribution of academic year was also similar in conditions (p = 0.367). Prior XR experience differed between conditions, although the evidence for a difference was inconclusive (p = 0.054). Six of the 12 participants in the immersive condition reported no prior XR experience, compared with one of the 11 participants in the non-immersive condition. In non-immersive condition, eight participants reported prior XR experience and two were unsure. For the outcome measures, the mean engagement score was higher in the immersive condition (3.21, SD = 0.40) than in the non-immersive condition (2.91, SD = 0.21). Conversely, the mean attention control score was slightly lower in the immersive condition (28.17, SD = 4.02) than in the non-immersive condition (29.45, SD = 4.70).

**Table 3:**
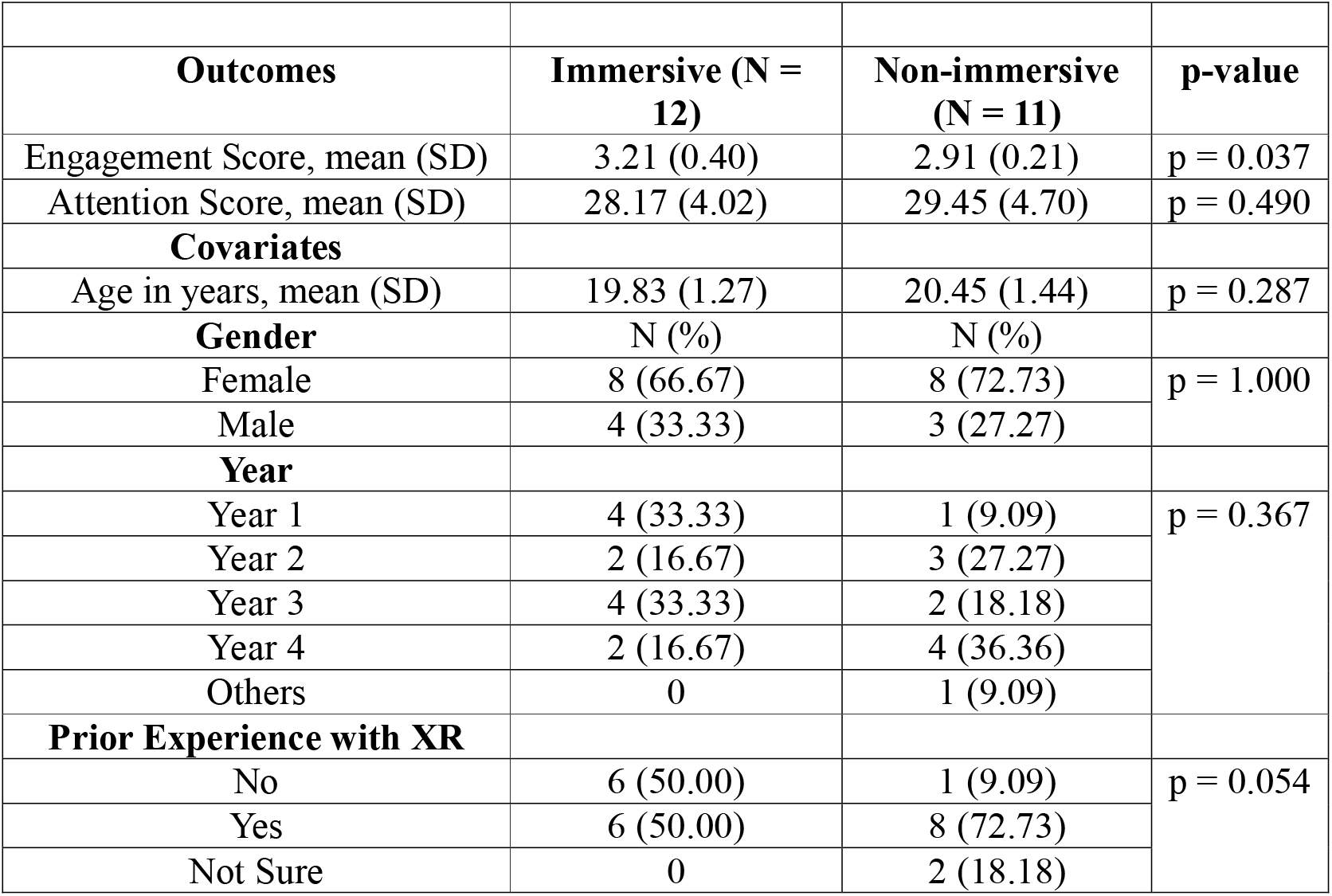
Baseline Characteristics of Participants.

| **Outcomes** | **Immersive (N = 12)** | **Non-immersive (N = 11)** | **p-value** |
|---|---|---|---|
| Engagement Score, mean (SD) | 3.21 (0.40) | 2.91 (0.21) | p = 0.037 |
| Attention Score, mean (SD) | 28.17 (4.02) | 29.45 (4.70) | p = 0.490 |
| **Covariates** |  |  |  |
| Age in years, mean (SD) | 19.83 (1.27) | 20.45 (1.44) | p = 0.287 |
| **Gender** | N (%) | N (%) |  |
| Female | 8 (66.67) | 8 (72.73) | p = 1.000 |
| Male | 4 (33.33) | 3 (27.27) |  |
| **Year** |  |  |  |
| Year 1 | 4 (33.33) | 1 (9.09) | p = 0.367 |
| Year 2 | 2 (16.67) | 3 (27.27) |  |
| Year 3 | 4 (33.33) | 2 (18.18) |  |
| Year 4 | 2 (16.67) | 4 (36.36) |  |
| Others | 0 | 1 (9.09) |  |
| **Prior Experience with XR** |  |  |  |
| No | 6 (50.00) | 1 (9.09) | p = 0.054 |
| Yes | 6 (50.00) | 8 (72.73) |  |
| Not Sure | 0 | 2 (18.18) |  |

## Feasibility Outcomes

Table 4 presents posterior estimates from Beta-Binomial models using uniform Beta (1, 1) priors, along with the posterior probabilities that each true proportion met the prespecified benchmarks. The estimated recruitment proportion was 0.52 (95% CrI: 0.43–0.60). The posterior probabilities that the true recruitment proportion was at least 40%, 50%, and 60% were 0.996, 0.638, and 0.026, respectively. Thus, recruitment was very likely to exceed the 40% benchmark, while the probability of reaching 60% was low.

**Table 4:** Feasibility Outcomes with Posterior Estimates and Benchmark Probabilities.

| **Feasibility Outcome** | **Observed** | **Posterior Mean** | **95% CrI** | **P (≥10%)** | **P (≥20%)** | **P (≥30%)** | **P (≥40%)** | **P (≥50%)** | **P (≥60%)** |
|---|---|---|---|---|---|---|---|---|---|
| Recruitment | 66/128 | 0.52 | 0.43, 0.60 | 1.000 | 1.000 | 1.000 | 0.996 | 0.638 | 0.026 |
| Participation | 23/66 | 0.35 | 0.24, 0.47 | 1.000 | 0.998 | 0.819 | 0.206 | 0.007 | 0.000 |
| Completion | 23/23 | 0.96 | 0.86,1.00 | 1.000 | 1.000 | 1.000 | 1.000 | 1.000 | 1.000 |

*Note: Estimates are from Beta-Binomial models with a uniform Beta (1, 1) prior. CrI- credible interval, and P (≥ x%) is the posterior probability that the true proportion is at least x%. Recruitment is the proportion of invited eligible students who were randomized, participation is the proportion of randomized students who attended, and completion is the proportion of attendees who completed all study procedures*

The estimated participation proportion was 0.35 (95% CrI: 0.24–0.47). The posterior probabilities that the true participation proportion was at least 30%, 40%, and 50% were 0.819, 0.206, and 0.007, respectively. These results suggest that participation was more likely to meet the lower benchmark than the higher ones. Of the 66 randomized students, 43 did not attend their scheduled sessions, making attendance the main feasibility challenge in this pilot trial.

All 23 participants who attended completed the study procedure and provided complete outcome data. The estimated completion proportion was 0.96 (95% CrI: 0.86–1.00), with a posterior probability exceeding 0.999 that the true completion proportion was at least 60%. Thus, completion was very likely to be high among participants who attended.

Table 5 presents the posterior estimates of the mean difference between engagement and attention control. Under the primary weakly informative prior, the posterior mean standardized between-condition difference in engagement (d) was 0.47 (95% CrI: −0.15 to 1.09), indicating that the mean engagement score was estimated to be 0.47 standard deviations higher in immersive condition than in the non-immersive condition. The posterior probability of a positive effect was 0.93, indicating moderate but not conclusive evidence that engagement was higher under the immersive condition. Under the skeptical prior, the estimated difference was smaller (d = 0.28, 95% CrI: −0.20 to 0.75; posterior probability of a positive effect = 0.87), whereas the non-informative prior yielded a larger estimate (d = 0.78, 95% CrI: −0.01 to 1.60; posterior probability of a positive effect = 0.97). Although all three estimates supported immersive delivery, the 95% CrIs included zero, and the estimated difference varied across prior specifications.

**Table 5:** Posterior Estimates of the Standardized Mean Difference Between Conditions Under Three Priors.

| **Outcome** | **Prior** | **d** | **95% CrI** | **Pd** | **Converged** |
|---|---|---|---|---|---|
| Engagement | Weakly Informative, normal (0, 0.5) | 0.47 | - 0.15, 1.09 | 0.93 | TRUE |
|  | Skeptical, normal (0, 0.3) | 0.28 | -0.20, 0.75 | 0.87 | TRUE |
|  | Non-informative, normal (0, 10) | 0.78 | -0.01, 1.60 | 0.97 | TRUE |
| Attention | Weakly Informative, normal (0, 0.5) | -0.16 | -0.80, 0.47 | 0.70 | TRUE |
|  | Skeptical, normal (0, 0.3) | -0.09 | -0.58, 0.40 | 0.65 | TRUE |
|  | Non-informative, normal (0, 10) | -0.28 | -1.14, 0.59 | 0.74 | TRUE |

*Note: d is the standardized mean difference, immersive minus non-immersive. The probability of direction is the posterior probability that d has the same sign as its posterior median. The primary analysis used the weakly informative prior.*

For attention control, the posterior mean standardized between-condition difference under the primary weakly informative prior was −0.16 (95% CrI: −0.80 to 0.47), indicating an estimated mean attention control score 0.16 standard deviations lower in the immersive condition than in the non-immersive condition with a posterior probability of a negative effect of 0.70. The skeptical prior yielded a similar estimate (d = -0.09, 95% CrI: −0.58 to 0.40; posterior probability of a negative effect = 0.65), while the non-informative prior yielded (d = -0.28 95% CrI: −1.14 to 0.59; posterior probability of a negative effect = 0.74). All three 95% CrIs included zero, indicating substantial uncertainty about the direction and magnitude of the between-condition difference. The posterior distributions and Trace Plots are presented in Appendix 6 in the supplementary document.

## Discussion

This pilot randomized controlled trial evaluated the feasibility of delivering a group-based activity to undergraduate students through an immersive XR platform compared with a web-based video platform. The primary objective was to assess the feasibility of the trial procedures, while the secondary and exploratory objectives were to estimate between-condition differences in engagement and attention control. There were three main findings that emerged. First, about half of the eligible students invited responded and were randomized, but only about one third of those randomized attended their scheduled session. Second, every student who attended completed the group-based activity and provided complete outcome data. Third, the engagement estimates supported immersive delivery under all three priors, although their size was uncertain and every CrIs included zero, whereas the attention control estimates showed no clear difference between conditions. These findings suggest that the study procedures could be implemented among students who attended, but that attendance needs to be addressed before a definitive trial. The engagement results provide a preliminary finding that warrants further investigation, rather than evidence that immersive delivery improves engagement. This distinction is important because the study was designed as a pilot and feasibility trial, not as a definitive test of effectiveness. In keeping with recommendations for pilot trials, its principal contribution is to identify procedural challenges, estimate relevant parameters, and inform the design of a definitive RCT study (Eldridge et al., 2016).

### Feasibility of the Trial Procedures

Of the 128 eligible students emailed to provide their availability, 66 (51.6%) responded and were randomized. The posterior mean recruitment proportion was approximately 0.51 (95% CrI: 0.42–0.59), with a posterior probability of 0.57 that the true proportion was at least 50% and 0.02 that it was at least 60%. These results suggest that recruitment through email, social media, and poster-based outreach was achieveable among students, although there was little evidence that the true recruitment proportion reached the higher benchmarks.

The findings can be considered alongside previous research on recruiting university students and young adults. In a mixed-methods study of first-year college students, recruitment rates ranged from 4.9% to 64.7% across schools, reflecting variation in settings and recruitment strategies (Guastaferro et al., 2024). A review of 96 studies also identified social media as a feasible source of recruitment for young adults (Darko et al., 2022). The recruitment proportion observed in this study falls within the range reported by Guastaferro et al. (2024) and supports the practical use of multiple outreach channels in student research. However, comparisons should be interpreted cautiously because recruitment definitions, eligibility criteria, and study requirements differ across studies. For example, the review by Darko et al. (2022) reported greater difficulty recruiting participants for clinical trials than for non-interventional studies. Recruitment into a trial involving an actual mental health intervention may therefore differ from recruitment into this study, which tested the delivery format using a non-therapeutic activity.

After randomization, only 23 of the 66 randomized students attended and participated in their scheduled sessions, corresponding to a participation proportion of approximately 0.36 (95% CrI: 0.25–0.48). The posterior probability that participation reached 30% was 0.84, compared with 0.23 for a threshold of 40% and 0.009 for a threshold of 50%. This observed attendance was similar in both conditions (34.3% and 35.5%). Hence, the main feasibility challenge was not the difference in attendance between the delivery formats, but the substantial loss of participants for their scheduled session.

This finding is relevant to the design of a future group-based intervention. Unlike an individually accessed digital intervention, a scheduled group session requires participants to be available at a particular time and may depend on several participants attending together. A student may be interested in a study and willing to be randomized but subsequently find it difficult to attend because of competing academic or personal commitments. In the Present study, sessions were scheduled between April 1 and May 1, 2026, toward the end of the academic year. Academic demands may have contributed to non-attendance, but reasons for absence were not collected, so this explanation remains speculative.

In contrast to participation, group-based activity completion was high among attendees, all 23 participants completed the study procedures and provided complete outcome data. Under the Beta-Binomial model, the posterior mean completion proportion was approximately 0.96 (95% CrI: 0.86–1.00), with a posterior probability exceeding 0.999 that the true completion proportion was at least 60%. These findings indicate that once participants attended, the procedures could be completed as planned.

This result is encouraging given that digital interventions can encounter technical difficulties that interfere with participation or continuation (Borghouts et al., 2021; Kouijzer et al., 2023). It is also consistent with a pilot crossover trial of immersive virtual reality involving nursing students, which reported promising feasibility while identifying technical issues, equipment comfort, and cybersickness as considerations for future implementation (Gosselin et al., 2025).

The present study extends this early feasibility evidence to a small-group based activity delivered through an immersive platform. This observed completion rate requires careful interpretation. It applies to the 23 students who attended, not to all 66 randomized students. It therefore indicates that completion was high conditional on attendance; it does not establish that the overall pathway from randomization through participation to completion was highly successful. Similarly, completion demonstrates that participants were able to complete the procedures, but does not establish acceptability, comfort, or willingness to participate in repeated sessions. The sessions lasted 45–60 minutes, and participants remained seated throughout. The tolerability of longer sessions or repeated exposure was con considered in this study.

The distinction between recruitment, participation, and completion is consequently important. The study showed that the procedures could be delivered and completed among attendees, but the low participation proportion limited the proportion of randomized students who contributed outcome data. The predefined feasibility benchmarks help characterize this pattern without reducing each outcome to a single pass-or-fail judgement (Abbade et al., 2018). For the main RCT, the priority is to preserve the procedures that worked while addressing the transition from randomization to participation. Acceptability, comfort, and technical problems should also be measured directly rather than inferred from completion alone.

### Engagement

Engagement was higher in the immersive condition than the non-immersive condition with a standardized mean difference of 0.47 (95% CrI: −0.15 to 1.09). Although the interval included zero, the posterior probability that the true difference supported immersive delivery was 0.93. The estimate varied with the prior specification and ranged from 0.28 to 0.78 across the three priors. These results suggest that immersive delivery probably produced higher engagement, but the magnitude of the difference is uncertain.

The direction of this effect is consistent with some earlier findings and inconsistent with others. Two mechanisms support the higher engagement observed. The first is environmental isolation, because head-mounted displays block out the surrounding room and direct attention into the activity (Fusco & Tieri, 2022; Hepperle & Wölfel, 2023; Yousefdeh & Oyelere, 2024) The second is social presence, a study reported that shared virtual spaces can strengthen the sense of being present with others (Dey et al., 2024). Neither mechanism was measured in this study, so neither can be confirmed. Other studies point in the opposite direction, and a review described the evidence for an engagement advantage of XR as mixed across populations (Bonneterre et al., 2025). A pilot trial in nursing students found no significant difference in engagement or satisfaction between immersive virtual reality and standardized patient simulation, although students valued the immersive features (Gosselin et al., 2025). Similarly, a recent meta-analysis concluded that the effects of immersive simulation on emotional outcomes remain inconclusive (Li et al., 2026). A comparison of immersive and desktop virtual reality also found that the headset produced greater presence but also greater cognitive load and less learning, which shows that a stronger sense of presence does not guarantee a better outcome (Makransky et al., 2019). The present estimate is compatible with both bodies of evidence, because the credible interval included small negative as well as large positive differences. The studies that found no difference also used small samples, different comparators, and different outcomes, which limits direct comparison. The present estimate should therefore be interpreted as preliminary support for immersive delivery and not as evidence of an engagement advantage.

The group delivery format of this study also warrants comment. Unmet needs for social connection are among the reported reasons for disengagement from digital interventions (Borghouts et al., 2021; O’Connor et al., 2016), and multi-user virtual reality increases presence and co-presence compared with two-dimensional screens (Dey et al., 2024). The higher engagement in the immersive group is consistent with this explanation, but this current design did not test for this, because presence and social connection were not measured and the group format was identical in both conditions. De Sanctis et al., (2026) noted that group delivery allows one facilitator to reach several participants at once. The sessions in this study included only two to four participants, so the trial shows that a small group session can be run in a headset but not how well the approach would scale to larger groups. Testing larger groups and measuring social presence directly would be needed to determine whether immersive delivery offers a practical way to reach more students with the same staff time.

### Attention Control

The estimated standardized between-condition difference in attention control was small and negative, indicating slightly lower scores in immersive condition. Under the primary weakly informative prior, the posterior mean difference was d = −0.16 (95% CrI: −0.80 to 0.47), and the posterior probability that the difference was negative was 0.70. The estimates under the skeptical and non-informative priors were also negative (d = −0.09 and d = −0.28, respectively), and all three credible intervals included zero. These results do not provide clear evidence that either delivery format improved or reduced attention control. Because attention control was an exploratory outcome, the estimates should be interpreted as preliminary.

An immersive headset might be expected to reduce distractions from the surrounding physical environment and thereby support attention during an activity (Fusco & Tieri, 2022), However, the measure used in this study assessed attention control as a broader individual capacity and not attention during the activity itself (Derryberry & Reed, 2002). A single exposure to an immersive environment is unlikely to change such a capacity, and a post-session questionnaire cannot capture moment-to-moment fluctuations in attention. The absence of a clear difference may therefore reflect a mismatch between the construct measured and the immediate mechanism through which delivery format could affect attention. Future studies should use objective measures collected during the activity, such as electroencephalography, to assess attention through neural markers such as frontal theta and alpha power.

A second possibility is that immersion introduces competing demands. The sensory richness of a headset and the need to operate unfamiliar equipment may require additional cognitive resources, which could offset any benefit from reduced environmental distraction. The finding of Makransky et al., (2019) that immersive delivery produced greater cognitive load despite increased presence provides a plausible basis for this interpretation. Cognitive load and attention during the activity were not measured in the present study, so this explanation remains hypothetical.

Finally, the small analytic sample limits the precision of the attention control estimates. The credible intervals are compatible with differences in either direction, including no meaningful difference, so the negative posterior means should not be interpreted as evidence that immersive delivery impairs attention control. Future studies could measure attention during the activity alongside post-session measures of broader attentional capacity, which would help to distinguish immediate attentional demands from more general attention-control characteristics.

### Use of Bayesian Method in a Pilot Trial

The Bayesian approach was appropriate for the exploratory objectives of this pilot because it allowed the magnitude and uncertainty of the between-condition differences to be described directly. Instead of reducing the results to a dichotomous decision based on a significance threshold, the analysis estimated the posterior distribution of each effect and the probability that it was positive or negative. This is particularly useful in pilot and feasibility research, where the sample is often too small to estimate effects precisely and the purpose is to inform the design of a definitive trial and not to establish effectiveness (Maleyeff et al., 2025; Willan & Thabane, 2020).

Because no directly comparable estimate of the engagement difference between immersive and web-based delivery was available, the primary analysis used a weakly informative prior for the condition effect. Sensitivity analyses then examined how the estimates changed under a more skeptical prior and a non-informative prior. The engagement estimate ranged from 0.28 to 0.78 across these specifications, indicating that its magnitude depended in part on the prior assumptions. Reporting this variation makes the influence of modelling choices transparent and is consistent with recommendations for reporting Bayesian analyses (Kruschke, 2021). Bayesian methods do not add information that a small sample lacks, but they describe the uncertainty.

These results also illustrate an important limitation of Bayesian estimation, which is that it cannot compensate for the limited information available from a small sample. The posterior distributions still reflected substantial uncertainty, and the sensitivity analyses showed that the engagement estimate was not stable across priors. The appropriate conclusion is therefore not that the Bayesian analysis established an effect, but that it quantified the uncertainty and showed how conclusions varied under plausible alternative assumptions. For the feasibility outcomes, the posterior probabilities associated with graded benchmarks similarly provided a more informative description than a single pass-or-fail decision. Together, these analyses provide preliminary estimates that can inform future study design, while leaving the question of effectiveness to a definitive trial.

### Strengths and Limitations

A key strength of this study was its randomized comparison of immersive and non-immersive delivery using the same group-based activity. Activity content, facilitator instructions, intended group size, session duration and data collection procedures were standardized across conditions, which reduced differences unrelated to the planned delivery formats. Participants were not told their allocation until their session, the feasibility outcomes and benchmarks were defined in advance, and the study followed reporting guidance for pilot RCTs (Eldridge et al., 2016). In addition, all attendees provided complete outcome data, and sensitivity analyses showed how far the engagement and attention control estimates depended on the prior specifications.

Among the limitations of this study is the small analytic sample comprising of 23 participants which limits both precision and generalizability. The sample was restricted to undergraduate students aged 18 to 23 years and was predominantly female, so the findings may differ in other student populations, among people seeking mental health support, or in settings with different access to immersive technology. The small sample also prevented assessment of whether the effect of delivery format differed across participant characteristics. Participants were randomized before attending their scheduled sessions, and outcome data were available only for those who attended, so the outcome comparison was based on a subset of the randomized sample. Participants and facilitators could not be blinded to the delivery condition, because a head-mounted display is visibly different from participation through a laptop. Engagement was self-reported immediately after the session, so participants’ expectations or preferences may have influenced their ratings. Although, a familiarization period was included, but it does not rule out a novelty effect. Engagement also showed greater variability in the immersive condition than in the non-immersive condition, which could reflect heterogeneous responses to immersive delivery, although the sample is too small to identify the source. The analysis assumed equal residual variability in the two conditions, and future analyses should examine whether variability differs by condition and whether the modelling assumptions adequately represent the observed data. Participants attended sessions in groups of two to four, but clustering by session was not modelled because only nine sessions were conducted. If participants within the same session responded similarly because of shared group dynamics or facilitation, treating observations as independent could understate the uncertainty of the estimates. The small number of sessions also limits reliable estimation of session-level variation. A future trial should include enough sessions to evaluate clustering and, where feasible, incorporate session-level variation into the analysis. Finally, the activity was a non-therapeutic stand-in used to examine delivery format separately from mental health content. This design helped isolate the practical experience of immersive and non-immersive group delivery, but it limits clinical interpretation, because the study cannot establish whether immersive delivery improves mental health, well-being or engagement with evidence-based therapeutic intervention. A single-session engagement rating also does not establish sustained participation in a multi-session program. These limitations define the scope of the present findings and the questions that a definitive trial should address.

### Implications for a Definitive Trial

The most immediate priority for a definitive trial is to improve attendance between randomization and the scheduled session. Only about one third of randomized students attended, so a future study should not assume that the recruitment proportion observed here will translate into a comparable analytic sample. Potential strategies include offering a wider range of session times, scheduling around academic demands, sending automated reminders, confirming availability close to the session and recording reasons for non-attendance, and these strategies should be evaluated and not assumed to be effective. Because the activity is delivered to a group, scheduling should also account for the need to assemble participants at compatible times.

The timing of randomization should be reconsidered. In this study, students were randomized before attending, so allocation occurred before it was known who would contribute outcome data. A future study could confirm availability and attendance before randomization, where compatible with the study objectives and ethics requirements, which would reduce the number of randomized participants who do not attend and could allow prior XR experience to be balanced more effectively among participants. Any change should preserve allocation concealment and avoid selection procedures that compromise the intended comparison. The appropriate design depends on whether the primary objective is to estimate the effect of assignment among all randomized participants or to compare delivery formats among participants who attend.

Sample size planning should avoid relying uncritically on the pilot engagement estimate. Pilot effect estimates are imprecise and can be overly optimistic, particularly when based on small samples (Kraemer et al., 2006; Lancaster et al., 2004), and the variation in the engagement estimate across priors reinforces this concern. Instead of treating d = 0.47 as a known effect, a definitive trial should define the smallest between-condition difference that would be practically meaningful and use it to guide sample size planning. The pilot estimates and CrIs can inform plausible scenarios, but the final calculation should be based on a clearly justified target effect and the planned analysis. Recruitment and attendance should also be accounted for separately when estimating the number of students who need to be approached, randomized and included in the analysis.

Prior XR experience should be measured carefully and considered in the randomization and analysis plan. If attendance is confirmed before allocation, stratification may help balance prior experience among participants entering the trial. If randomization must occur earlier, the study should plan for post-randomization non-attendance and specify how baseline imbalances among attendees will be reported and interpreted. Any adjustment strategy should be prespecified and proportionate to the sample size, because a small study cannot reliably support extensive subgroup analyses.

Future trials should measure engagement longitudinally and should not rely on self-report alone. Engagement could be assessed after each session and supplemented with behavioural indicators such as session attendance, completion of intervention components, time spent participating and structured facilitator ratings. These measures would help to distinguish initial enthusiasm from sustained engagement, consistent with conceptualizations of engagement as involving both experience and behaviour (Perski et al., 2017). If presence or social connection is proposed as a mechanism, these constructs should be measured directly and not inferred from engagement scores alone. Attention during the activity should also be assessed with a measure more closely aligned with the immediate attentional processes of interest.

Finally, the next stage should evaluate immersive delivery within an evidence-based mental health or well-being program and in a population for whom that program is intended. The present study deliberately used a non-therapeutic activity with a general undergraduate sample, which allowed the delivery experience to be examined without differences in therapeutic content. However, a definitive trial should include students seeking support or otherwise eligible for the intended intervention, use a structured therapeutic program, and assess clinical or well-being outcomes alongside engagement. Such a study could examine whether immersive delivery influences engagement with therapeutic content, whether engagement is sustained across sessions, and whether any engagement differences are associated with meaningful outcomes (Montagni et al., 2020; Harith et al., 2022). Progression to that stage should be accompanied by a clear plan to address attendance, assess acceptability and quantify the resources required to deliver group sessions.

## Conclusion

This pilot trial showed that undergraduate students who attended could complete the group-based activity and study procedures in both delivery formats, but participation after randomization was a substantial challenge. The engagement estimates favoured immersive delivery, although their magnitude were uncertain and varied across prior specifications. The attention control estimates did not provide clear evidence of a difference between conditions. These findings do not establish that immersive delivery improves engagement or mental health outcomes, and they should be interpreted as preliminary estimates that identify design issues for a definitive trial. The principal contribution of this study indicates that a small-group activity can be delivered to students through an immersive XR platform, and it identifies participation as a key problem to solve before the approach is evaluated in a multi-session mental health program. A subsequent trial should improve participation procedures, base its sample size on a predefined effect size and not on the pilot estimate alone, measure engagement across repeated sessions, and evaluate the intervention in its intended population. Such a trial would allow the central question raised by these findings to be tested directly. That question is whether immersive delivery can support sustained engagement with group-based mental health support, and whether this engagement translates into meaningful benefit for students.

## Data Availability

The data used in this study is available upon reasonable request

