## Supplementary file for "A Pilot Randomized Controlled Trial of Immersive versus Non-immersive Group-Based Activity: Effects on Engagement and Attention Control"

**Appendix 1**

**A Pilot Randomized Controlled Trial of Immersive versus Non-immersive Group-Based Activity: Effects on Engagement and Attention Control**

**Recruitment Survey**

1. Please provide your university email address.
2. What is the name of your university?
3. What is your gender
   a. Male
   b. Female
   c. Non-binary
   d. Prefer not to say
4. What is your age in years?
5. Have you used immersive extended reality technologies (e.g., virtual reality, augmented reality, or mixed reality)
   a. Yes
   b. No
   c. Not sure
6. If yes above, briefly describe your experience (e.g., gaming, educational tool, research, etc)

**Appendix 2:** Activity Record Sheet

| Citizen scientist ID (Four digit) | **Baseline – (2 min)** | | **Group-based Activity (45-60 min)** | | **Endline (2- min)** | | **Comments** |
| --- | --- | --- | --- | --- | --- | --- | --- |
|  | start time | end-time | start time | end-time | start time | end-time |  |

**Appendix 3**

**Appendix 3:** Sign in document – This will be printed and filled in by the principal scientist

| **Full name** | **University Email** | **Sign-in time** | **Signature** | **Sign-out time** | **Signature** |
| --- | --- | --- | --- | --- | --- |

**Appendix 4**

**Post-engagement Survey**

**Socio-demographic Characteristics**

1. What is your age in years?
2. What is your gender?
   a. Male
   b. Female
   c. Non-binary/third gender
   d. Prefer not to say
3. What year of education are you
   a. Year 1
   b. Year 2
   c. Year 3
   d. Year 4
   e. Others
4. Which digital platform tool did you use today?
   a. Immersive Technology Platform
   b. Non-immersive Technology Platform
5. How much did the digital tool match what you expected?
   a. 1 (Not at all) – 4 (Somewhat) – 7 (Exactly as expected)
6. What device do you have?
   a. Apple watch & iPhone
   b. Brainbit Headband
   c. Meta headset
7. What number is on your [ device above]
8. What is your assigned ID:

**User Engagement Questionnaire Short Form (UES- SF)**

The items on this survey are to assess your engagement level. Please indicate how strongly each statement apply to you

1. I lost myself in this experience
   a. Strongly Disagree
   b. Disagree
   c. Neither agree nor disagree
   d. Agree
   e. Strongly Agree
2. The time I spent in the meeting just slipped away
   a. Strongly Disagree
   b. Disagree
   c. Neither agree nor disagree
   d. Agree
   e. Strongly Agree
3. I was absorbed in this experience
   a. Strongly Disagree
   b. Disagree
   c. Neither agree nor disagree
   d. Agree
   e. Strongly Agree
4. I felt frustrated while using the platform for the meeting
   a. Strongly Disagree
   b. Disagree
   c. Neither agree nor disagree
   d. Agree
   e. Strongly Agree
5. I found the platform confusing to use
   a. Strongly Disagree
   b. Disagree
   c. Neither agree nor disagree
   d. Agree
   e. Strongly Agree
6. Using this digital platform was taxing
   a. Strongly Disagree
   b. Disagree
   c. Neither agree nor disagree
   d. Agree
   e. Strongly Agree
7. The digital platform meeting was attractive
   a. Strongly Disagree
   b. Disagree
   c. Neither agree nor disagree
   d. Agree
   e. Strongly Agree
8. The digital platform was aesthetically appealing
   a. Strongly Disagree
   b. Disagree
   c. Neither agree nor disagree
   d. Agree
   e. Strongly Agree
9. The digital platform meeting appealed to my senses
   a. Strongly Disagree
   b. Disagree
   c. Neither agree nor disagree
   d. Agree
   e. Strongly Agree
10. Using this digital platform for this meeting was worthwhile
    a. Strongly Disagree
    b. Disagree
    c. Neither agree nor disagree
    d. Agree
    e. Strongly Agree
11. My experience was rewarding
    a. Strongly Disagree
    b. Disagree
    c. Neither agree nor disagree
    d. Agree
    e. Strongly Agree
12. I felt interested in the experience
    a. Strongly Disagree
    b. Disagree
    c. Neither agree nor disagree
    d. Agree
    e. Strongly Agree

**Modified Attention Control Scale Short Form (ATC- SF)**

Here are some different ways that people can feel about working and concentrating. Please indicate how strongly each statement applied to you

1. When using the digital platform for meetings, I still get distracted by events around me
   a. Almost never
   b. Sometimes
   c. Often
   d. Always
2. When trying to focus my attention in the meeting, I have difficulty blocking out distracting thoughts
   a. Almost never
   b. Sometimes
   c. Often
   d. Always
3. I have a hard time concentrating when I am excited about something
   a. Almost never
   b. Sometimes
   c. Often
   d. Always
4. I can quickly switch from one task to another
   a. Almost never
   b. Sometimes
   c. Often
   d. Always
5. It takes me a while to get really involved in a new task
   a. Almost never
   b. Sometimes
   c. Often
   d. Always
6. It is difficult for me to coordinate my attention between listening and speaking when using the digital platform for the meeting
   a. Almost never
   b. Sometimes
   c. Often
   d. Always
7. I can become interested in a new topic very quickly when I need to
   a. Almost never
   b. Sometimes
   c. Often
   d. Always
8. I have a hard time coming up with new ideas quickly
   a. Almost never
   b. Sometimes
   c. Often
   d. Always
9. After being interrupted or distracted, I can easily shift my attention back to what I was doing before
   a. Almost never
   b. Sometimes
   c. Often
   d. Always
10. It is easy for me to alternate between two different activities.
    a. Almost never
    b. Sometimes
    c. Often
    d. Always

**Appendix 5:** Posterior Distribution and Trace Plot of Engagement and Attention

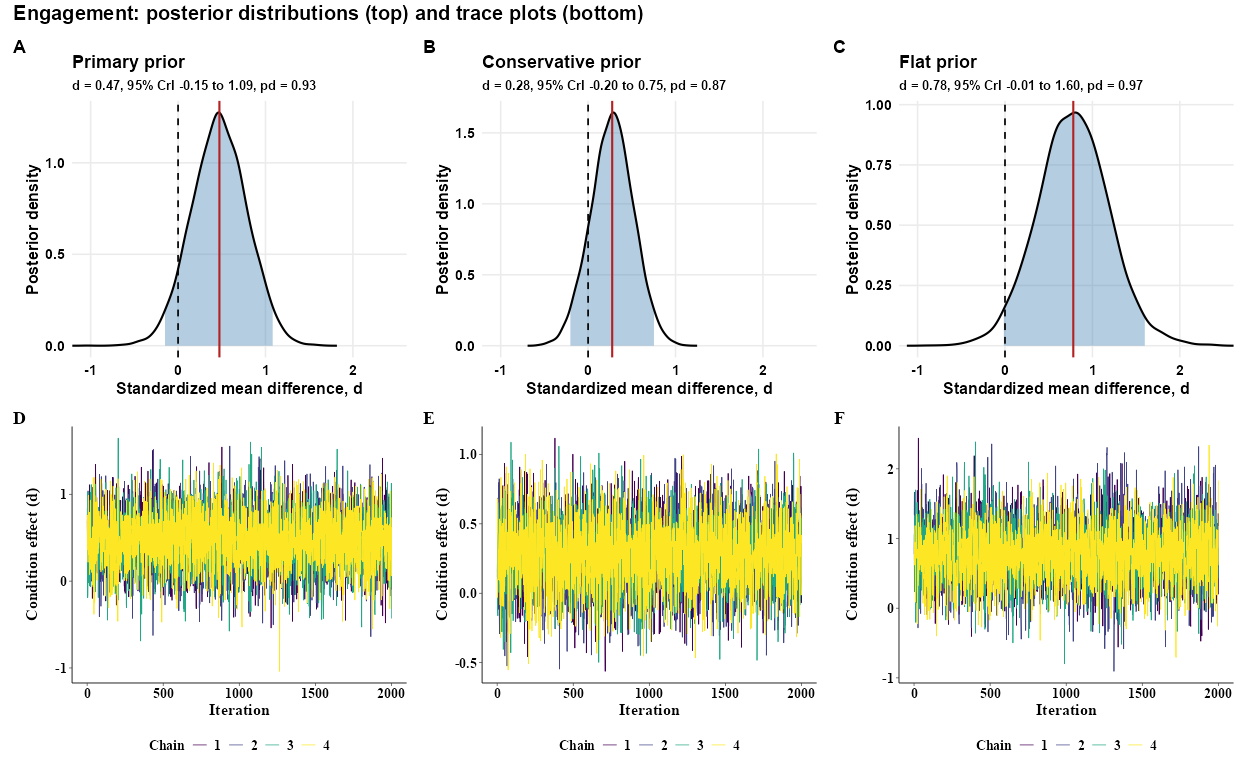

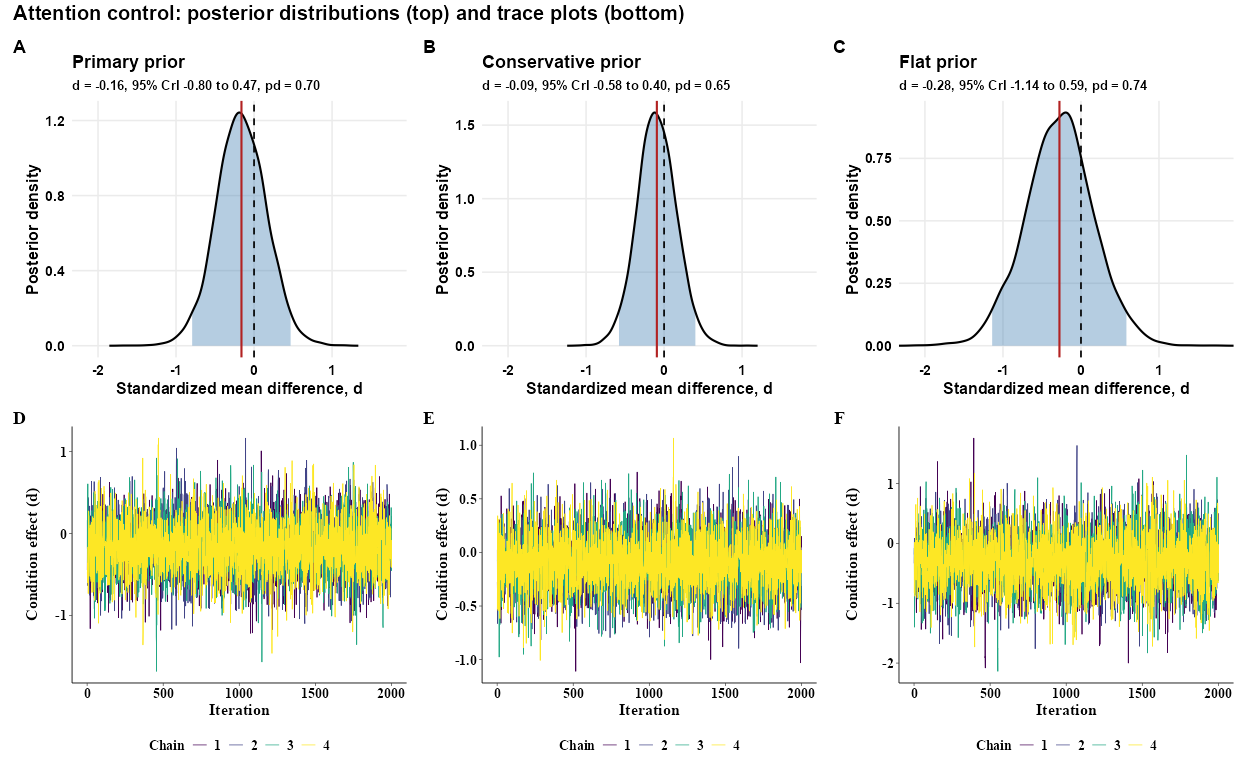
